# Enriching interpretation of pediatric patient-oriented clinical trial data with participant and family perspectives

**DOI:** 10.64898/2026.12.16.26370270

**Authors:** Alicia Hilderley, Maya Pajevic, Alana Ramsay, Michael Sametz, Dejana Nikitovic, Nicole Ruest, Adam Kirton

## Abstract

**Background:** Patient partners engaged on patient-oriented clinical trial teams are rarely simultaneously trial participants. However, post-trial data interpretation may be enhanced by the firsthand experience of trial participants.

**Objective:** To enrich the data interpretation of a pediatric patient-oriented clinical trial with the input of participants and their families.

**Methods:** We conducted a mixed-methods cross-sectional study comprised of a quantitative survey followed by qualitative semi-structured interviews. Survey questions and interview guides were co-developed with patient partners. Clinical trial results were shared via live and recorded webinars with blinded participants and families, who were subsequently invited to the survey and interview to explore interpretations of trial findings and outcome relevance. Survey data were summarized using descriptive statistics. Interview transcripts were analyzed inductively using content analysis.

**Results:** Nineteen participants (21% of those enrolled in the trial) completed the survey, eight of whom participated in interviews. While 68% of survey respondents agreed with the researchers’ interpretation of results, additional explanations were offered in both the surveys and interviews. Interviewees identified important outcomes that were not measured in the trial.

**Conclusion:** Incorporating participant and family perspectives following trial completion provides valuable insights to refine the interpretation of findings and inform future trial outcome selection to enhance the relevance of clinical research.

## INTRODUCTION

Engaging patients, families, and/or knowledge users as partners in research is increasingly recognized as a prerequisite to designing, executing, and interpreting patient-oriented research.^1^ Patient and family partners are not typically study participants to maintain a clear distinction between partner and participant roles.^2^ Although considered best practice, this approach limits opportunities for participants to inform the interpretation and translation of findings, despite their unique firsthand insights into the study.

Engaging participants in clinical trial data interpretation is similar to member-checking, a method used in qualitative research. Member checking is commonly used to increase the validity of the study and establish trustworthiness by ensuring that participants’ voices are accurately represented. It provides participants with an opportunity to comment on the accuracy and interpretation of the data, encouraging an alternative interpretation.^3,4^ As part of the process, participants are asked to confirm the accuracy and meaning of the researcher’s findings and interpretations.^4^ Applying member-checking to quantitative research may enhance the meaningfulness of outputs by directly asking participants if data interpretation resonates with their experience, while providing the opportunity for participant, family, and knowledge user perspectives that might otherwise be overlooked by researchers.

The opportunity to review results with participants may also offer insights to inform future trial design. Researchers can learn about the salience of trial outcomes and learn of any changes that were not assessed but were observed by participants. Further, researchers can also learn how trial results may impact feelings around trial participation. Within pediatric clinical trials, patient and parent preferences for experimental treatments are well established as influencing trial participation decisions.^5^ Whether or not participants’ expectations were realized may alter their feelings around past and future decisions to enroll in a randomized clinical trial.

Herein, we describe a multicenter, double-blind, phase III randomized controlled trial (RCT) that provided an ideal opportunity to engage participants in data interpretation. The trial aimed to determine whether the addition of neurostimulation to upper extremity therapy enhanced outcomes for children with unilateral cerebral palsy, a lifelong motor impairment primarily on one side of the body. Participants were randomly assigned to receive daily sham or active neurostimulation during a 10-day camp-based intervention of upper extremity therapy. The results of the trial did not confirm a hypothesis of superiority, as both groups improved without a statistical difference in gains.^6^ The lack of significant group differences called for critical reflection and highlighted a need for participant insights.

Our primary objective was to augment data interpretation of a pediatric patient-oriented clinical trial with the input of participants and their families. We also aimed to learn participants’ perspectives on the trial outcomes and learn whether participation in the clinical trial influenced their desires for future research involvement.

## METHODS

This was a mixed-methods cross-sectional study, with a quantitative survey followed by qualitative semi-structured interviews. The Conjoint Health Research Ethics Board of the University of Calgary gave ethical approval (REB23-1592) for this as a separate study from the clinical trial. All participants provided implied consent electronically before participating in the survey and interview. Three patient partners were engaged in the design, analysis, and interpretation of this study and are listed as co-authors (AR, MP, MS). Their time was compensated following the guidelines of the CHILD-BRIGHT Network. Reporting follows relevant guidelines for patient engagement (GRIPP2-SF)^7^, e-surveys (CHERRIES)^8^, and qualitative data (COREQ)^9^.

### Participants and blinding

The 89 participants with unilateral cerebral palsy who were enrolled in the concluded multi-site RCT trial (NCT03216837, ClinicalTrials.gov) and their families were invited to participate in this study. Participants, families, and researchers remained blinded to individual group assignments until after data collection for the current study concluded.

### Clinical trial summary

Full details of the concluded clinical trial are published elsewhere.^6^ In brief, participants were randomly assigned to receive daily sham or active neurostimulation during a 10-day camp-based intervention of upper extremity therapy. Therapy content was individualized to each participant’s goals within a peer-supported environment. Co-primary outcomes evaluated upper extremity function^10^ and goal achievement.^11^ Secondary outcomes assessed quality of life, social support, and loneliness. Results showed significant improvement in both groups without any significant group differences. Researchers concluded that the addition of neurostimulation did not enhance outcomes of upper extremity therapy.

### Communication of clinical trial results

The research team conducted two webinars to share the clinical trial results. Invitations to attend the webinars were sent via mail or email to the caregivers of all clinical trial participants, as per the site’s ethical approval for participant communication. Webinar content was co-developed with patient partners. The principal investigator of the clinical trial (AK) delivered the webinars in February 2024, scheduled in the early evening in two time zones corresponding to trial sites. A recording was available for those who could not attend the webinars.

The webinar content used plain language, targeting a grade 8 level of comprehension.^12^ Content first reviewed the research question, trial design, intervention, and participants. The process of randomization and justification for blinding was explained. Group results were then shared for the co-primary and secondary outcomes. Simplified graphs were accompanied by plain language summaries. At the end of the webinar/recording, participants and families had the option to complete an online survey to share their feedback on results and data interpretation.

### Survey data collection

The survey was created and administered via Qualtrics (Provo, UT) and was open for three months from February to April 2024. Survey questions were co-developed with patient partners and are available in the Supplemental Materials. Following a CAPTCHA and an implied consent form, there were four pages of questions, estimated to take 10-15 minutes. The first page included four demographic questions, which were not linked to the remaining survey questions. Page two included six closed-ended questions that asked about feelings and interpretations of trial results. Page three included three close-ended questions about the importance of outcomes and about continued connection with other participants or with research projects. There was one additional adaptive closed-ended question displayed if connections were not made or were desired. A final page had an optional open-ended question for respondents to share any other thoughts, which was used to inform the interview guide but not formally analyzed.

The research team and patient partners tested survey functionality. The following settings were enabled: bot detection, indexing prevention, and finishing later using the same link. Multiple entries were permitted from the same IP address, as family members could complete the survey individually. Survey participants were offered a $15 gift card as a token of appreciation.

### Interview data collection

An option to be contacted for a semi-structured interview was within the implied consent form for the survey. Participants, parents/guardians, and other family members were invited to participate in the interview. They were contacted via email up to three times to confirm interest and schedule the interview. Interview guides were co-developed with patient partners. Open-ended interview questions asked about feelings and thoughts about the trial results and interpretation. Questions also asked about whether the dissemination of results could be improved. The interview guide is shared in the Supplemental Materials. The interviews were conducted online using Zoom. Each interview was conducted between February and April 2024 by one female interviewer (NR or AH) based on availability and/or avoiding having an interviewer previously known to the participant(s). Interviewees remained blinded to their clinical trial group allocation until after all interviews were concluded. Interview participants were offered a $25 gift card as a token of appreciation.

### Data analysis

Quantitative survey data were summarized using the appropriate descriptive statistics using Jamovi v2.6.35 (the jamovi project, https://www.jamovi.org). Likert-scale response options were numerically coded for analysis. Audio-recorded interviews were transcribed verbatim using Zoom and then de-identified for analysis. Interview transcripts were uploaded to NVivo 14 (Lumivero, Denver, USA) and analyzed inductively using content analysis.^13^ Transcripts were coded by two female researchers (AH, DN) with doctoral degrees in rehabilitation sciences and anthropology, respectively, and training and experience with qualitative analysis. Coders read interview transcripts multiple times to gain familiarity and generate initial codes. Interview transcripts were coded independently, with coders meeting weekly to discuss progress, refine codes, and resolve discrepancies that occurred. Once all interviews were analyzed, coders generated the themes by grouping codes. Results of the analysis were presented to the research team, including patient partners.

## RESULTS

After sharing information about the webinars, 39 unique email addresses registered to attend one of the webinars and/or to receive the recording. Between the two webinars, 21 emails were registered, and 15 people attended. To distinguish roles, “respondent” denotes survey participants, “interviewee” interview participants, and “participant” children enrolled in the clinical trial.

### Survey results

The survey was accessed 36 times, with 19 surveys completed by separate families based on demographic data. There were no partially completed surveys, with only one question with a skipped response (n=1, Figure 1b). The response rate was 49% when considering the 39 email addresses that registered for webinars, and 21% when considering the total potential of 89 clinical trial participants. There were respondents from each year and city of the clinical trial. Participant characteristics are presented in Table 1.

**Figure 1.**
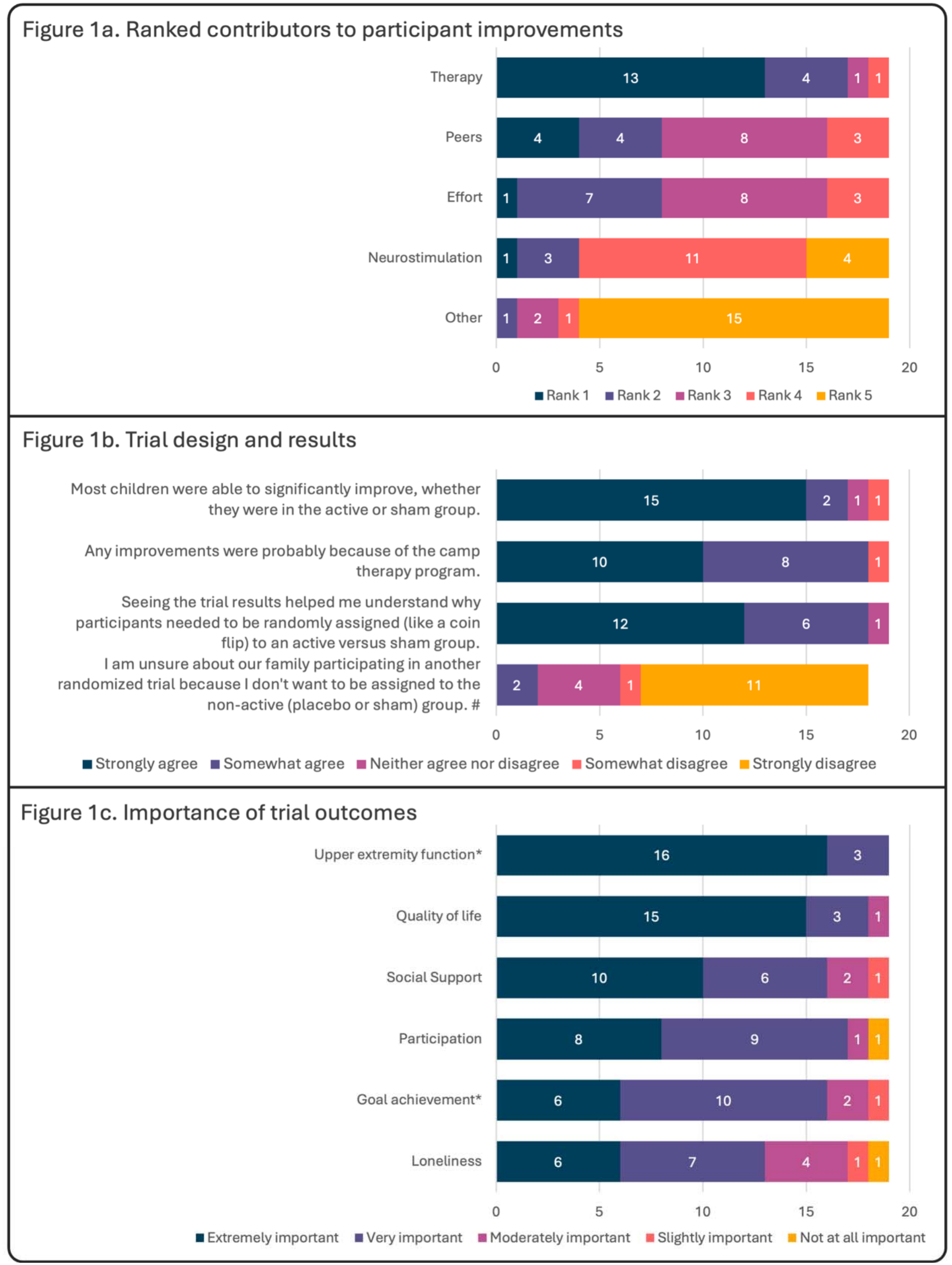
Survey Responses.

**Table 1.** Participant characteristics.

|  | **Clinical trial (n=89)** | **Survey (n=19)** | **Interviews (n=8)** |
|---|---|---|---|
| Participant age at consent | Median 10 (IQR 3)<br>Range 6 to 18 | Median 13 (IQR 5)<br>Range 9 to 25 | Median 11 (IQR 4.75)<br>Range 9 to 25 |
| City of trial participation | Edmonton (n=26, 29%)<br>Calgary (n=41, 46%)<br>Toronto (n=22, 25%) | Edmonton (n=11, 58%)<br>Calgary (n=7, 37%)<br>Toronto (n=1, 5%) | Edmonton (n=6, 75%)<br>Calgary (n=2, 25%) |
| Year of trial participation | 2022 (n=30, 34%)<br>2019 (n=22, 25%)<br>2018 (n=27, 30%)<br>2017 (n=10, 11%) | 2022 (n=6, 32%)<br>2019 (n=6, 32%)<br>2018 (n=3, 16%)<br>2017 (n=4, 21%) | 2022 (n=3, 37.5%)<br>2019 (n=3, 37.5%)<br>2018 (n=2, 25%) |
| Role |  | Mother (n=12, 63%)<br>Participant & Mother (n=3, 16%)<br>Mother & Father (n=2, 11%)<br>Participant (n=1, 5%)<br>Father (n=1, 5%) | Mother (n=4, 50%)<br>Participant & Mother (n=2, 25%)<br>Mother & Father (n=1, 12.5%)<br>Participant (n=1,12.5%) |

Survey respondents reported that it was easy to understand the results presented in the webinar (n=13 “extremely easy”, n=4 “somewhat easy, n=2 “neither easy nor difficult”). Of the 19 respondents, 11 (58%) were surprised by the trial results. All respondents indicated that the results matched their individual experience.

The upper extremity therapy was ranked by 68% of respondents as the most important contributor to participant improvements, as depicted in Figure 1a. Time with peers was ranked most important by 21% of respondents, while participant effort and neurostimulation were each selected by 5%. Other lower-ranked contributors suggested by respondents included the constraint (n=2), engaging activities (n=1), and a plateau effect of children reaching their own limits for improvement (n=1).

Responses to questions around trial design and results are reported in Figure 1b. Upper extremity function was the most important outcome to respondents, as detailed in Figure 1c. Quality of life and social support were more important than the co-primary outcome of goal achievement.

Four respondents (21%) remained connected with other trial participants, eight respondents wished they had remained connected (42%), and seven respondents didn’t wish for connection (47%). Respondents’ interest in future research is depicted in Figure 2.

### Interview results

Fifteen survey respondents agreed to be contacted about interviews, and eight scheduled an interview. See Table 1 for interviewee details. Interviews averaged 20 minutes. We generated four themes: 1) The intervention and its impact, 2) Appreciation for research, 3) Feelings about results, and 4) Knowledge mobilization. Each code is detailed in Table 2, with example quotes provided in the Supplemental Materials.

**Figure 2.**
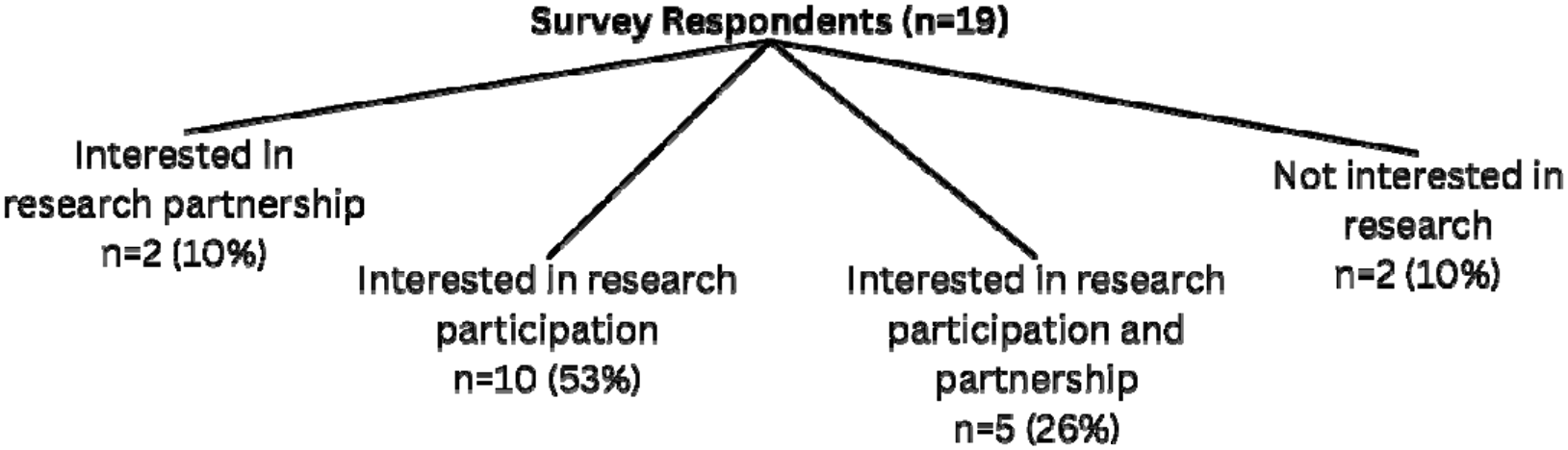
Future Interest in Research.

**Table 2.**
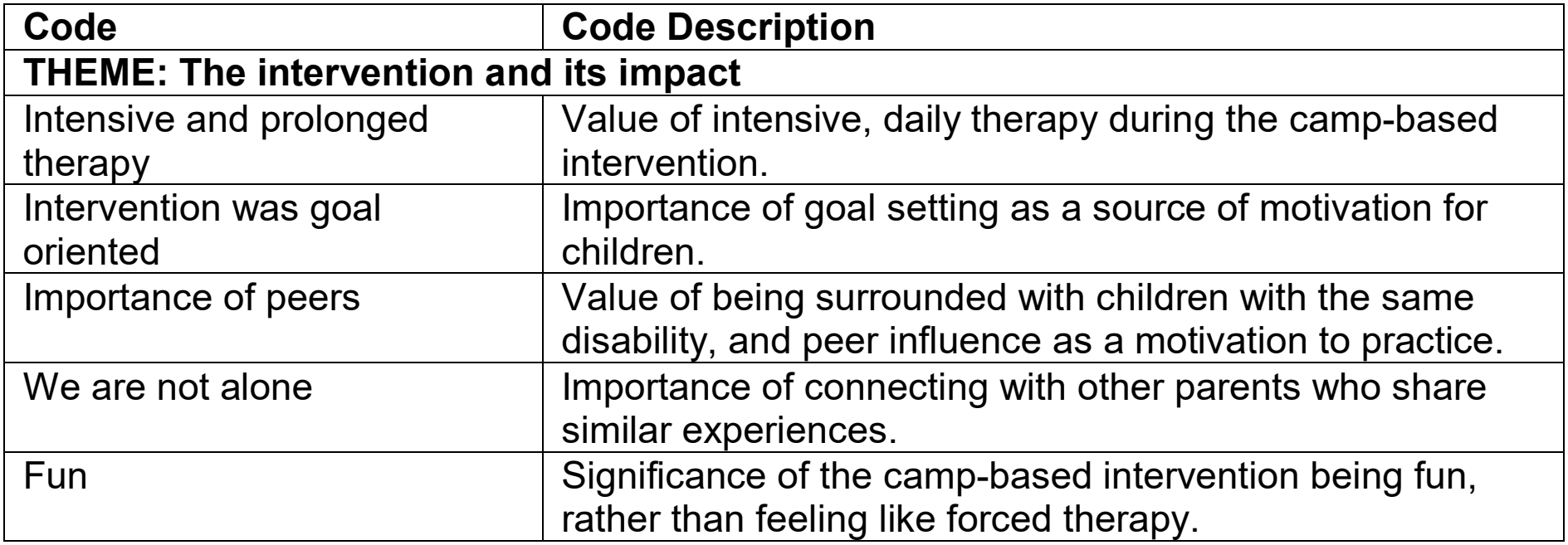
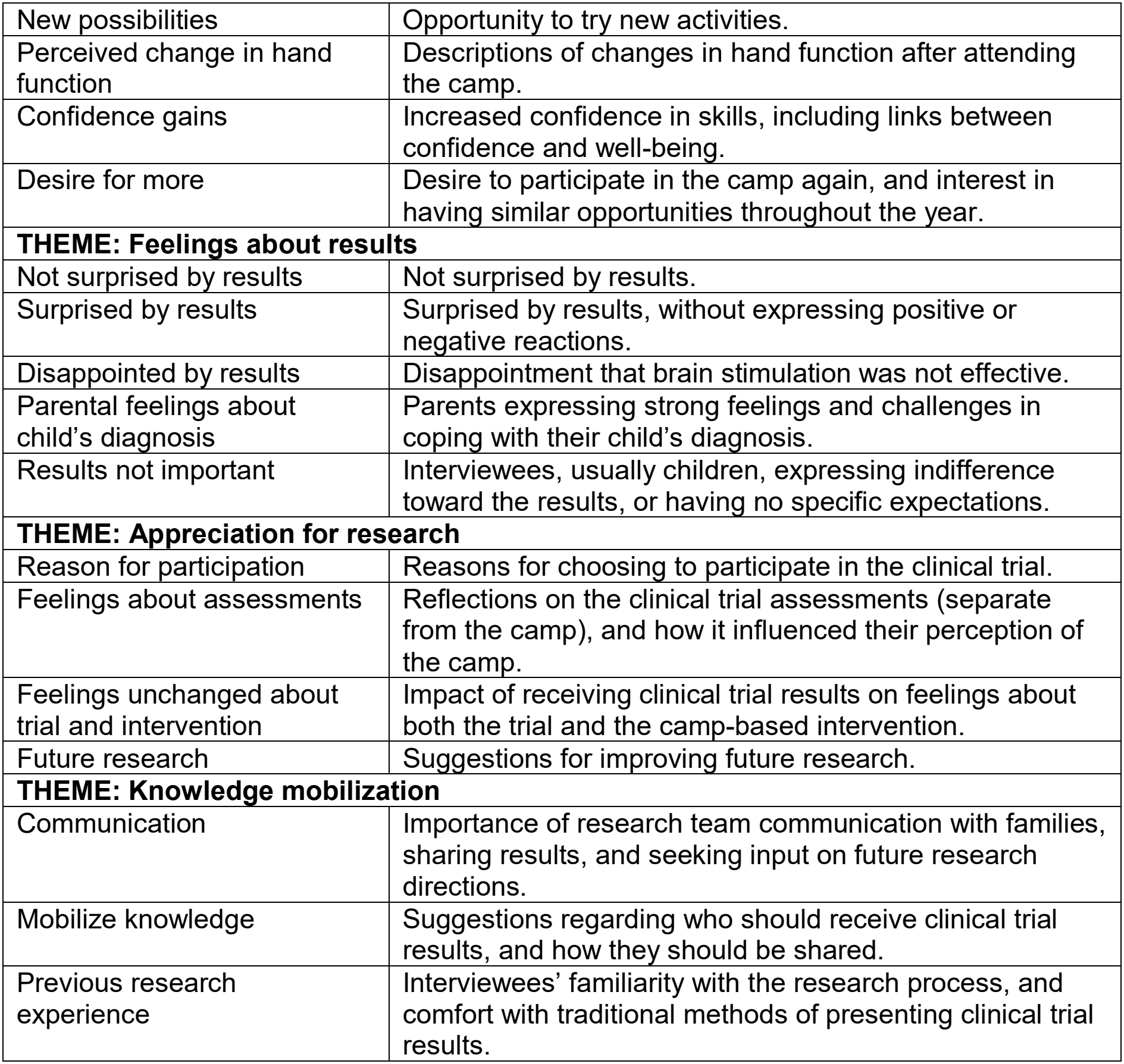
Overview of themes and codes.

#### The intervention and its impact

When discussing possible reasons for observed improvements, interviewees emphasized the importance of the intensive upper extremity therapy camp-based intervention. They also noted that setting individualized goals and working towards them was highly motivating for children.

Peers were another motivator, with the group setting discussed as positive for physical and psychosocial outcomes. Interviewees appreciated that children had the opportunity to meet others with the same disability, an experience that was a first for some. In some cases, participants formed friendships that were sustained after the study concluded. Parents also valued meeting other parents of children with hemiplegic cerebral palsy. They expressed that meeting other parents helped them feel less alone and offered an opportunity to exchange information and experiences.

The importance of fun was emphasized. Although it was a clinical trial, the intervention was delivered as an upper extremity therapy camp and did not feel like typical rehabilitation or research. Instead, it felt just like another camp. Children really enjoyed the activities and had the chance to try new things they might not have otherwise attempted. Some interviewees described significant and lasting improvements in upper extremity function following the study. However, others did not notice any changes in function or found that improvements were temporary. The effects of the study extended beyond upper extremity function. Interviewees described increased confidence in the skills acquired that persisted years later. Interviewees expressed a strong desire to repeatedly attend similar opportunities, if they were available.

#### Feelings about results

Interviewees’ feelings varied greatly about the finding that neurostimulation did not augment upper extremity therapy outcomes. Some interviewees were surprised but did not express strong positive or negative emotions; others were not surprised at all. These families shared that they enrolled in the study with an understanding that the purpose of the clinical trial was to evaluate neurostimulation and that research was needed to determine whether it was beneficial.

Other interviewees expressed disappointment in the results. They hoped that neurostimulation could help children with cerebral palsy gain more function. This disappointment was often discussed along with the emotional journey parents experience around their child’s diagnosis of cerebral palsy. They shared their experiences of processing their child’s disability and of embracing the idea that disability does not need to limit their child’s potential. Finally, some children had no expectations for the trial outcomes. As results were presented years after their participation, they had forgotten about the trial altogether.

#### Appreciation for research

Overall, interviewees described being part of the clinical trial as worthwhile. They also valued research, stating they decided to enrol in the trial for science. Some aspects of the clinical trial, specifically assessments, were described as challenging. The assessment days were long with many components, and not all children were comfortable the MRI. Despite any challenges, interviewees were able to separate any negative feelings from their overall appreciation for the trial and camp-based intervention. Finally, interviewees provided suggestions for future research. These included investigating long-term effects of intensive upper extremity therapy, effects of intensive therapy in adults, and using technology to allow children and families to conduct therapy independently at home.

#### Knowledge mobilization

Interviewees appreciated the research team sharing the clinical trial results, as well as opportunities to ask questions and to share their thoughts and opinions. They valued the webinar and how clearly the results were presented. Some interviewees acknowledged their own bias due to prior experience with research and familiarity with traditional ways of presenting results. They recognized that it might be challenging for individuals without research training to fully understand the graphs and figures that were presented.

They felt that the findings should be shared with other parents of children with cerebral palsy, as well as occupational therapists, physiotherapists, health centres, and cerebral palsy associations. Interviewees emphasized the importance of using various modes of communication to make information more accessible, especially for children. This included using plain language, visuals, pamphlets, short videos, and social media.

## DISCUSSION

This study demonstrates that systematically seeking input from participants and their families can enhance data interpretation in pediatric patient-oriented clinical trials. Participants and families shared insights uniquely available from those who participated in the trial. By sharing our approach, we hope to inform future trialists about the value of engaging participants in the interpretation of trial results.

In our clinical trial, we concluded that the addition of neurostimulation did not augment upper extremity therapy outcomes. Researchers attributed improvements to the therapy itself, which most survey respondents agreed with. However, peers and child effort were also highly ranked as contributors to trial results. Other explanations were discussed in interviews, including the importance of fun, new activities, confidence, and motivation to achieve goals.^14^ This study demonstrates that intentionally returning results to trial participants for their insights can confirm or challenge interpretations of the average treatment effect, while also identifying alternative perspectives that researchers may have overlooked or that were not captured in the original trial findings.

Seeking insights from participants and their families does not replace patient engagement across all stages of patient-oriented research, but we have shown that it can meaningfully inform data interpretation as well as future trial design. Our methods align with recent qualitative member checking recommendations that emphasize the importance of methods that elicit meaningful feedback.^15^ For example, we provided written and verbal options for participants to freely share new and critical ideas. Through this, we gained insights into outcome selection for future trial design. Survey respondents prioritized quality of life, social support, and participation over the trial’s co-primary outcome of goal achievement. Interviewees identified important outcomes that were not captured in the original trial, like fun and confidence. Our methods provide a way to guide future outcome selection toward participant priorities.^16^

Encouragingly, most participants indicated they would join a future clinical trial. This willingness may in part reflect participants’ positive camp-based intervention experiences and perceived improvements. The positive impact of the trial went beyond the direct effects, with some parents sharing how their perspective of their child’s disability had evolved.^17,18^ Desires to ‘fix’ impairments shifted to a strength-based appreciation for what their child was able to do, including previously unimagined activities.^19,20^ As a patient partner on our research team articulated: “*having cerebral palsy doesn’t mean you can’t do things, it just means you do things differently*”. Separately from their positive experience, some parents shared disappointment that neurostimulation did not increase the effectiveness of upper extremity therapy. Given the strong understanding of trial results, these findings may be explained by the hype cycle model. The hype cycle model describes an experience of inflated expectations followed by disillusionment with technological innovations.^21^ Our study demonstrates that participant expectations can be elevated, even when researchers follow ethical guidelines to avoid therapeutic misconceptions and overestimate benefits.^22^ This emphasizes the importance of clinical trials of ongoing transparent communication with participants to temper expectations.

This study was conducted seven years after the clinical trial began (including 2 years of pandemic-related suspension), which may have contributed to the low participation rate in the survey and interviews. In fact, some children interviewees had forgotten about the trial due to the time elapsed since they were participants. Most survey respondents and interviewees were parents who had not personally participated in the intervention. As parent proxy-reported outcomes can differ from children’s self-reported outcomes,^23^ children may have offered different interpretations of the trial results. While this clinical trial’s length was extended due to pandemic interruptions, challenges may be the same for any multi-year trial. Conducting knowledge mobilization activities during multi-year clinical trials, such as sharing regular newsletters, may help maintain child and family interest over time.

The webinar was a planned end-of-study knowledge mobilization activity, with our patient partners very involved in shaping its design and talking points to tailor content to children and families. Gaps in our initial dissemination plans were highlighted by interviewees who emphasized the importance of using multiple non-academic formats tailored to diverse knowledge users. Their suggestions guided us to conduct webinars for clinicians and to create infographics and individualized participant summaries. Post-trial participant insights were highly informative for expanding our knowledge mobilization approach.

By sharing our methods, we aim to inform future trialists about the value and feasibility of collecting post-trial participant input. Although our survey and interviews were designed post hoc, future studies could plan a priori to incorporate post-trial data collection within the main clinical trial protocol and consent process. Our interview results underscore the value of open-ended questions, but we recognize that the time and resources required may not be practical for participants and research teams. A survey with close- and open-ended questions may be a more practical approach.^15^ Regardless of the method, patient partners engaged throughout the trial are integral to designing approaches that effectively capture post-trial participant insights.

## Conclusions

Our findings demonstrate the value of incorporating participant and family perspectives into the interpretation of patient-oriented clinical trials. Their reflections provided contextual insights that extended beyond standard outcome reporting and highlighted considerations that may otherwise remain unrecognized. Embedding structured plans to seek participant insights around results may strengthen clinical trial interpretation and inform future trial design to enhance the relevance of clinical research to children and families.

## Data Availability

ll data produced in the present study are available upon reasonable request to the authors with evidence of research ethics board approval.

## Acknowledgements

We thank the children and families for dedicating time and effort to participate in this study.

## Notes

### Competing Interest Statement

The authors have declared no competing interest.

### Author Declarations

Conjoint Health Research Ethics Board (CHREB) of the University of Calgary gave ethical approval for this work.

