## Supplemental Material for "Enriching interpretation of pediatric patient-oriented clinical trial data with participant and family perspectives"

This supplement has been provided by the authors to give readers additional information about the work.

Corresponding author:
**Adam Kirton** MD MSc FRCPC
Cumming School of Medicine, University of Calgary
Pediatric Neurologist, Alberta Children's Hospital
28 Oki Drive NW, Calgary, AB, Canada T3B 6A8
403.955.7816
adam.kirton@ahs.ca

### Survey questions

1. How old is the clinical trial participant now?

2. What city did they participate in?

Toronto
Edmonton
Calgary

3. What year did they participate in clinical trial camp?

2017
2018
2019
2022

4. Who is contributing to survey replies?

Participant
Mother
Father
Other: __________________________________________________

5. Were you surprised by the clinical trial results?

No
Yes

6. Do the group results match your individual experience?

No
Yes

7. How easy was it to understand the results?

Extremely difficult
Somewhat difficult
Neither easy nor difficult
Somewhat easy
Extremely easy

8. Optional: Do you have any feedback about the explanation of the results?

9. What do you think contributed to participant improvements? Please drag to order options from most important (1) to least important.

______ Time with other kids at camp
______ Brain stimulation
______ How hard I tried to improve
______ The practice with occupational therapists
______ Other:
______ Other:

10. Based on the results of the clinical trial, please indicate your level of agreement with the following statements:

| | Strongly disagree | Somewhat disagree | Neither agree nor disagree | Somewhat agree | Strongly agree |
|---|---|---|---|---|---|
| Most children were able to significantly improve, whether they were in the active or sham group. | ☐ | ☐ | ☐ | ☐ | ☐ |
| Any improvements were probably because of the camp therapy program. | ☐ | ☐ | ☐ | ☐ | ☐ |
| Seeing the results helped me understand why participants needed to be randomly assigned (like a coin flip) to an active versus sham group. | ☐ | ☐ | ☐ | ☐ | ☐ |
| I am unsure about our family participating in another randomized trial because I don't want to be assigned to the non-active (placebo or sham) group. | ☐ | ☐ | ☐ | ☐ | ☐ |

11. How important were the outcomes to you?

| | Not at all important | Slightly important | Moderately important | Very important | Extremely important |
|---|---|---|---|---|---|
| Hand function | ☐ | ☐ | ☐ | ☐ | ☐ |
| Goal attainment | ☐ | ☐ | ☐ | ☐ | ☐ |
| Quality of life | ☐ | ☐ | ☐ | ☐ | ☐ |
| Social support | ☐ | ☐ | ☐ | ☐ | ☐ |
| Loneliness | ☐ | ☐ | ☐ | ☐ | ☐ |
| Participation | ☐ | ☐ | ☐ | ☐ | ☐ |
| Other: | ☐ | ☐ | ☐ | ☐ | ☐ |

12. Did you stay connected with other clinical trial families?

No
Yes

*Display this question:*

*If Did you stay connected with other families? = No*

Do you wish you had connection with other clinical trial families?

No
Yes

13. Would you like continued connection with research projects? Select all that apply.

Yes, as a partner with lived experience who is a member of a research team
Yes, as a participant in a research study
No

14. Do you have other thoughts you want to share about the clinical trial results?

### Interview guide

Introduction: [Welcome, introductions, and thank the participants as they sign in to the meeting]

- I am a researcher at the University of Calgary
- I am going to audio record our discussion. All information gathered during this interview is confidential, which means that when we talk about the results, we will not tell people who you are, and if we quote you, will not use your name.
- We won’t link any of your answers today to your clinical trial participation.
- We are interested in understanding your family’s thoughts about the trial results.
- I have some questions I will ask, but there are no right or wrong answers. I am here to learn from you and want to understand your thoughts.
- If there is a question you do not want to answer, you don’t have to answer it. If you want to stop or pause at any point you can do that too, just let me know.
- Is there anything you would like to ask me before we start?

[start the Zoom audio recording]

To start off, can you let me know how old you are now? [participant answers]
And which year and city did you participate in the trial?

Before we talk about trial results, do you want me to briefly recap the webinar?

- [If yes] Children significantly improved their hand function and attained their goals, whether they were in the sham (fake) tDCS or real tDCS group. Scores also significantly improved for hand impairment, quality of life, loneliness and social support. These changes were observed 6 months after the camp was over.
- [If no] Let’s get started.

1. How would you explain the trial results?
   - Why do you think children improved?
   - Were you surprised by any of the results?
2. What do these results mean to you?
   - Have your feelings about the trial changed?
   - Do the results make sense with your family’s experience?
3. How could we improve the explanation of results?
   - Was anything hard to understand?
4. How else would you like us to share results?
   - Things like infographics, videos etc.
   - Who do you think should know about the results?
5. Do you have other thoughts you want to share about the trial results?
6. Do you have new ideas or questions for future research projects?
7. Is there anything else you would like to share?

Thank you for your participation [stop audio recording]. This has been very helpful; we really appreciate you being a part of this study. If you have any questions, feel free to contact me. Thank you again for participating.

**Supplementary Table 1. Example quotes**

| **Code** | **Participant’s voices** |
| --- | --- |
| **THEME: The intervention and its impact** | |
| Intensive and prolonged therapy | *So I think that a large portion of it was pushing them into attempting activity with their non dominant hands and actually pushing them to work towards something. And you know, giving them motivation towards that end. (Parent, P01)*<br><br>*I had to use my left arm all the time, and I had to rely on it more. (Child, P02)*<br><br>*Well, just like anything when you're giving them concentrated therapy for that extensive amount of time. We're going to see improvements, cause they were given that opportunity to do it almost like daily school therapy, like we do that to train the brain at same thing that we were training their body and building those pathways at that point in time. So it was just the extensiveness of it, I guess. (Parent, P06)* |
| Intervention was goal oriented | *He's [child] a pretty goal oriented kid, and he had some goals around his sporting activities and the things that he likes to do. So I think that's pretty motivating for him. (Parent, P03)*<br><br>*I think it was very well done, and it kind of crossed over many goals for the kids which I absolutely loved. (Parent, P06)* |
| Importance of peers | *And then being in it with a group of your peers. And you know I saw some of the activities that they did, which were like, you know, makes it really competitive and really fun and engaging a lot more motivation to do the exercises or the training program which for sure can only help. (Child, P03)*<br><br>*I think, having similar developing children around them was a huge thing. I think comfortability was huge and also confidence because of being in the group, like everyone else, is in the exact same boat. I think that was huge. Yeah, I think that's what I would say. (Parent, P05)*<br><br>*He met lots of kids like him. Yeah. And he was surprised, like, Oh, I'm not alone. Then we have like kids like me. Yeah. So they work with one arm. Yes, like, we helping each other. Yeah. And it, I think it's a big support for him. (Parent, P07)* |
| We are not alone | *So I'm so appreciated we attended. We went to Calgary and we met lots of people. So this is good. Yeah. So we're not alone in this with this problem, (Parent, P07)* |

| | |
|---|---|
| Fun | *[…]I know [Participant name] loved the camp and the way it was structured. He had a lot of fun, like as a camp activity, not, you know, and he's done various camps over the years for sports and other things, but I think the quality of the camp as an experience, was probably a good factor in motivating the kids during the exercise. I didn't observe any of that, but I do know he had a lot of fun at the camp, and so he really enjoyed it. He was disappointed when it ended. And he's never expressed that for other camps[…] (Parent, P02)*<br><br>*He learned lots of things, how to cooking. And yeah. And it was fun. Yeah, really, fun. (Parent, 07)* |
| New possibilities | *Her best memory will be the camp days, that's all. The crafts she made, and all the thing she got to try for the first time, and then she will come to home and ask me to try more, like the gymnastics. Without that I would never think of she can do it. (Parent, P04)*<br><br>*She had so much fun. She still has a little passport thing she was given. She still has the art stuff. I have some of it up in my office, you know, like it was. It was cool like the hands-on camp part of it was super cool. (Parent, 05)* |
| Perceived change in hand function | *I was surprised that I really felt in observing [Participant name] and his movement of his left hand in particular, over the last year since the since the study, I was convinced he had the treatment. And it had made a big difference, because I didn't feel there was another. I guess it just seemed like he had done so well. And his, you know he plays competitive basketball. He's on the senior team that when or went to the city championships just last week, and they're heading to provincial. So this is very competitive level basketball, and he's one of only 3 grade elevens that made the senior team. So he's performing as an athlete and in that sport that requires both hands. And I don't. I don't know. You have to ask [participant name], but I don't think his coaches even know he has cerebral palsy. (Parent, 02)*<br><br>*Maybe a bit. I don't know. (Participant, 03)*<br><br>*[…] she never used to like spontaneously like use her hand as like a first thought. But now to open the fridge, it's like a first thought. Or a cupboard. (Parent, P05)* |
| Confidence gains | *And she felt so confident about herself doing the gymnastic. I like the confidence she grown from all these activities. […] all the activities are modified according to their ability level, so all their experiences do it. You can do it, and then you did it. So all the like, all the process, are positive, and after the constant positive reinforcement they definitely grow. They're confident. (Parent, P04)* |

| | |
|---|---|
| Desire for more | *I absolutely would have encouraged [participant name] to go again, for sure, even with, like, you know, different degrees, or amounts of incorporated therapy, like more or less. no, I we would have considered all of those options, I think, and would really have encouraged [participant name] to do it. (Parent, 03)*<br><br>*I think it was a great opportunity. I wish they, I wish we had the opportunity to have more camps like that for them to make extensive therapy more enjoyable, I guess, for them, right and not lonely […]. (Parent, P06)* |
| **THEME: Feelings about results** | |
| Not surprised by results | *it shows me that I, having this like directive therapy and stuff and having objective based and goal oriented therapy for individuals is super helpful, and it's great. And then the fact that again that the tDCS. Wasn't or was shown as statistically ineffective as an addition was just a news. It doesn't. It just means that we have to keep looking, you know, and that there doesn't mean that there's no other ways to use it or other interventions that could help with improving the results. (Child, P01)*<br><br>*Well, the whole point of doing the study was to find out whether the stimulation worked or not, so I guess it was kind of wait and see on that and knowing that he'd probably push himself in a peer group. I guess I'm not really surprised. (Parent, P08)* |
| Surprised by results | *I was surprised that the treatment group wasn't a significant fact like that. I was surprised that I really felt in observing [child’s name] and his movement of his left hand in particular, over the last year since the since the study, I was convinced he had the treatment. (Parent, P02)*<br><br>*The results weren't as expected, but they're still amazing. (Parent, 05)* |
| Disappointed by results | *I don't know if I was surprised. I hope to hear that the whatever the brain thing had more of an impact. But seems like it didn't, from the data that I saw, anyway. But yeah, I mean, I hope that that was the case. (Parent, 03)*<br><br>*I was, yeah, little discouraged at the same time, cause you know what I mean. It was an idea that maybe we could move forward and even gain more function. But yeah, disappointed, I guess. […] The potential of you know what I mean. Further success for those kids with CP. (Parent, P06)* |
| Parental feelings about child’s diagnosis | *That's a thing [gymnastic] I've never thought she will do, or she's able to do. […] She did a lot of things that really shocked us. Not just surprised, really shocked us. […] I start to realize that,* |

| | |
| --- | --- |
| | *though they were born with a sort of disability, but we shouldn't set a limit to them. They should be able to try everything, and they will find their own way to manage it. (Parent, P04)*<br><br>*He's sayin: mom, I was a disability. I person with disability, and you need acceptance. So and it's hard emotional. (Parent, P07)* |
| Results not important | *I was curious. And then I completely forgot about it. (Child, P03)* |
| **THEME: Appreciation for research** | |
| Reason for participation | *[…} For science. (Child, P03)* |
| Feelings about assessments | *The MRI experience so [participant name] was 9, I think, was terrifying for him. And in retrospect. I'm like, oh, there's probably more we could have done to prepare him for that experience. (Parent, 03)*<br><br>*I don't remember the name of the machine, but the one where he asked to sit absolutely still, and it was. It was kind of the end of a long day, and it was 3 hours of not moving, and then the machine broke, and then like I, I know you try to get it over with in the shortest amount of time, but at the end of the day they're 9 years old. (Parent, P08)* |
| Feelings unchanged about trial and intervention (camp) | *No, no, no, because there was improvement. So I guess I was maybe because the study explained. You know how the treatment had been successful in adults, and this was a first trial looking at whether or not. So I guess I had a maybe a biased expectation that it would be effective. Because why wouldn't it also be effective for kids if it's been shown to be helpful for adults who have had strokes. Right? So but I think I actually, because [Participant name] got so much value out of the camp itself. Even if there hadn't been a significant effect. I don't, I mean I would still have considered it a positive experience for him. (Parent, 02)*<br><br>*But after the results, even though I wasn't, it wasn't what I was expecting. It helped kind of remind me that, like the other stuff was so important, too, and just the social aspect. (Parent, P05)* |
| Future research | *I wonder about the longer term access to more of these kinds of things as an adult. If they're, I mean, if these intensive therapies are, what really work, do they continue to work? And can you, [child’s name], can continue to get improvements by participating in those kinds of intensive exercises. (Parent, P02)* |
| **THEME: Knowledge mobilization** | |
| Communication | *I like the follow up email where we could look at the things, but kind of put, you know, visuals to what we had heard. (Parent, P05)* |

| | |
|---|---|
| Mobilize knowledge | *[…] maybe that would help like, if you did a second, a quicker version [of webinar]. (Parent, P02)*<br><br>*[…] the CP Association. They do a lot of stuff for these kids. And if it's if this is showing that kind of group therapy works better than individual. You might kind of help them tailor the programming. (Parent, P08)* |
| Previous research experience | *I was actually a summer student at stroke program. Right? So I was directly involved in a lot of studies and the statistics. And you know, I know more than the average participant. So it's hard for me to judge. You know what a typical participant would consider or challenging to understand. (Child, P01)*<br><br>*I used to be in university and doing all these research. So all these way looks so familiar with my experience. So I had no difficult reading all these graphs or figures. (Parent, 04)* |
